# Foundation model-based whole-slide image analysis in prediction of metastatic risk and clinical outcomes in cutaneous squamous cell carcinoma

**DOI:** 10.64898/2026.12.15.26370499

**Authors:** Lauri Heiskanen, Sartaj Ahmed Salman, Jutta Huvila, Jaakko S. Knuutila, Liisa Nissinen, Veli-Matti Kähäri, Pekka Ruusuvuori, Pilvi Riihilä

## Abstract

**Background:** Cutaneous squamous cell carcinoma (CSCC) is the most common skin cancer with metastatic potential. However, accurately identifying primary tumors at high risk of metastasis at the time of diagnosis remains challenging.

**Objectives:** To evaluate whether foundation model-based whole-slide image (WSI) analysis can predict metastatic risk and patient outcomes in CSCC using routinely collected tumor specimens.

**Methods:** We applied UNI2, a foundation model, together with attention-based multiple instance learning (ABMIL) for analysis of WSIs of primary CSCCs, including 58 non-metastatic CSCCs and 54 metastatic CSCCs. We assessed the ability of the models to predict metastatic risk and patient prognosis. WSI-based predictions were subsequently combined with clinical data to improve predictive performance, and prognostically relevant tissue features were characterized.

**Results:** The model distinguished metastatic from non-metastatic CSCCs with high performance (Area under the curve (AUC)=0.858, accuracy=0.753, sensitivity=0.775, specificity=0.733). Similar performance was observed when identifying rapidly metastatic tumors among all CSCCs. Across four independent models, attention heatmaps consistently highlighted prognostically relevant regions within the tumor microenvironment, underscoring the contribution of microenvironmental features to metastatic risk stratification. The addition of model-predicted metastatic status to an AJCC-8 T-stage T3 or higher (OR=96.00, 95%CI 12.98-2116.28, P<0.0001) significantly improved metastatic risk stratification compared with AJCC-8 staging alone (OR=13.42, 95%CI 4.00-52.65, P<0.0001). Furthermore, model-predicted metastatic status combined with established prognostic factors – Clark’s level or AJCC-8 stage – was significantly associated with poor clinical outcomes when two risk factors were present (P=0.0006 and 0.0020, respectively).

**Conclusions:** Together, these findings demonstrate that foundation model-assisted histopathological image analysis captures clinically and biologically relevant information beyond conventional clinicopathological assessment. This approach may improve metastatic risk stratification at the time of primary CSCC diagnosis and support more individualized patient management.

## INTRODUCTION

Cutaneous squamous cell carcinoma (CSCC) is the most prevalent skin cancer with metastatic potential^1,2^. Metastatic disease is associated with high morbidity and mortality, underscoring the need for improved risk stratification^2^. However, accurate identification of aggressive primary tumors with early metastatic potential at the time of diagnosis remains challenging^1^. Current risk assessment relies on clinicopathological features such as anatomical location, tumor size, perineural invasion and degree of differentiation^2^. Although these factors provide valuable prognostic information at the population level, they lack the precision needed to reliably identify individual primary tumors with increased risk of early or rapid metastasis^3,4^. As the global incidence of CSCC has risen over recent decades, the need for rapid and reliable methods to identify aggressive and metastasis-prone primary tumors has become increasingly important. From clinical perspective, novel approaches that enable early identification of such primary tumors could allow more timely and targeted treatment, as well as closer follow-up of patients at higher risk. At the same time, accurate risk stratification could improve resource allocation by reducing unnecessary intensive treatment and frequent monitoring in patients with more indolent disease.

Advances in computational pathology and artificial intelligence (AI) have enabled the extraction of complex spatial and morphological features from histopathological images, creating new opportunities to identify prognostically relevant patterns beyond conventional assessment. The integration of AI into image analysis in dermatopathology has progressed rapidly, with promising potential for the early detection and risk assessment of skin cancers, including CSCC^3,5,6^.

Modern AI and machine learning models require large, appropriately labeled datasets to identify patterns relevant to classification and prediction. Although fully autonomous systems have shown promising results, the most reliable performance is likely to be achieved through collaborative approaches that integrate AI-generated analysis with human expertise^5,7,8^. Despite recent advances in AI-based tools for skin cancer detection and prognostication, the limited use of external validation and the underrepresentation of diverse study populations continue to restrict the generalizability of many current models^7^.

Our previous study evaluated the predictive accuracy of AI for metastatic risk in CSCC, and demonstrated that AI can distinguish rapidly metastasizing primary tumors from non-metastatic tumors using hematoxylin and eosin (HE)-stained whole-slide images (WSIs)^6^. A recent study further improved metastasis risk prediction in CSCC by applying deep learning and computational histopathology to develop cSCCNet model based on digital pathology^3^.

More recently, pathology foundation models have provided pretrained image features for diagnostic and prognostic applications, although their performance varies across downstream tasks^9^. Foundation models are large, pre-trained architectures trained on extensive datasets. These models can subsequently be fine-tuned using additional data or used as feature extractors for specific tasks, such as predicting metastatic risk^9–11^. Alongside evaluating predictive performance, examining the tissue regions receiving high attention may help characterize the morphological patterns associated with model behavior. Such assessment can include both tumor tissue and the surrounding stroma^12^.

In this study, we present a proof-of-concept approach using a foundation model for AI-based analysis of histopathological images to distinguish metastatic CSCC (mCSCC) from non-metastatic CSCCs (non-mCSCC) at the time of primary tumor diagnosis, with additional analyses of rapid metastatic progression. We compare models trained using different tissue configurations and assess whether their predictions provide additional information alongside clinicopathological risk factors. In addition, we extend our previous study by assessing whole-slide attention maps and characterizing the tissue content and location of high-attention regions of interest (ROIs) in both mCSCC and non-mCSCC tumors, with particular attention to the distribution of attention between tumor and stroma^6^.

## MATERIALS AND METHODS

Expanded methods can be found in Appendix S1 (see Supporting Information).

### Research material

Formalin-fixed, paraffin-embedded primary CSCC samples were H&E-stained and scanned to generate WSIs. The cohort comprised 112 tumors from patients treated at Turku University Hospital: 54 mCSCC and 58 non-mCSCC tumors. Each tumor was represented by one WSI. Clinical and histopathological data were obtained from patient records^6^. Metastatic tumors were classified rapidly (≤180 days; n = 26) or slowly (>180 days; n = 28) metastasizing, using the threshold applied in our earlier study^6^. Follow-up extended for 5 years after primary diagnosis or until death. Tumor regions had previously been annotated by a dermatologist and reviewed by a pathologist. For the present analyses, the annotated tumor boundary was extended outward by 500 µm to define the adjacent stromal region around the tumor. Cohort characteristics are reported in Table S1.

### Computational framework

WSIs were divided into non-overlapping 256 × 256 patches and encoded using UNI2^13^, a pathology foundation model. Slide-level classification was performed using attention-based multiple instance learning (ABMIL)^14^, which aggregates patch-level features using learned attention weights. Attention maps were used to visualize the spatial distribution of patch-level attention weights. The computational workflow is shown in Figure S1, with further details in Appendix S1 (see Supporting Information).

### AI-based image analysis

Three classification tasks, mCSCC vs. non-mCSCC, rapid mCSCC vs. non-mCSCC, and rapid mCSCC vs. all other primary CSCCs, were evaluated across four tissue compartments: full WSI, tumor with adjacent non-tumor tissue, non-tumor tissue alone, and tumor alone. A separate model was trained for each tissue configuration and classification task. During evaluation, each model received the full WSI, regardless of the tissue configuration used for training. Detailed information on image analysis is available in Appendix S1 (see Supporting Information).

### Assessment of attention heatmaps

For the mCSCC versus non-mCSCC task, attention heatmaps were generated by the model to visualize attention weights during the model prediction. A dermatologist blinded to metastatic status and model predictions classified the spatial distribution of attention maps in relation to tumor and stroma (Fig. S2). Results were reviewed together with a pathologist. Category distributions were summarized descriptively by model and metastatic status (Fig. 4). Detailed assessment criteria and exclusions are provided in Appendix S1 (see Supporting Information).

### Morphological assessment of AI-selected ROIs

ROIs with the highest attention weights were characterized according to their tissue content and location (Fig. 7). Representative examples of different spot location and content classes are shown in Figure S3 and S4. The workflow for ROI selection, annotation, review, and generation of descriptive summaries is shown in Figure 8. ROIs from both correctly and incorrectly classified tumors were included. The resulting distributions were visualized and interpreted descriptively (Fig. 5), with additional summaries presented separately for correctly classified tumors (Fig. S5) and incorrectly classified tumors (Fig. S6). Detailed methods are provided in Appendix S1 (see Supporting Information).

### Risk factor models

A previously published conventional risk factor model (RFM) was used as a reference^6^. AI-predicted metastatic status for these analyses was obtained by fourfold cross-validation across the full cohort, with each tumor classified by a model trained without that tumor. AI-integrated risk models combining AI-predicted metastatic status with established clinical and histopathological parameters were constructed and compared with conventional RFM. For each risk model, numerical results including p-values, OR, 95 percent confidence intervals (CIs), AUC values, and overall model p-values are presented in Table 4. Detailed RFM definitions are provided in Appendix S1.

### Statistical Analysis

Statistical analysis was performed as indicated in Appendix S1.

## RESULTS

### AI-based image analysis accurately distinguishes metastatic CSCC from non-metastatic CSCC

The first classification task aimed to distinguish metastatic from non-metastatic cases using 112 WSIs (58 non-mCSCC, 54 mCSCC). The workflow for AI-based classification of WSIs is shown in Figure S1. The dataset was split into training, validation, and test sets in proportions of 70%, 15%, and 15%, respectively, with balanced class representation across all subsets. The test set included 17 primary tumors, including 8 mCSCCs and 9 non-mCSCCs. Full-slide analysis yielded the best overall performance, with a test area under the receiver operating characteristic curve (AUC) of 0.858 ± 0.102, accuracy of 0.753 ± 0.113, sensitivity of 0.775 ± 0.224, and specificity of 0.733 ± 0.127, indicating that slide-level features are most informative for metastasis prediction (Table 1 and Fig. 1). Tumor with adjacent non-tumor tissue produced comparable results (AUC 0.828 ± 0.119, accuracy 0.753 ± 0.138), suggesting that the peritumoral microenvironment provides complementary discriminative information. Notably, the non-tumor region alone retained strong predictive performance (AUC 0.821 ± 0.107, accuracy 0.753 ± 0.048), highlighting the prognostic relevance of stromal and immune components beyond the tumor boundary. In contrast, analysis of the tumor-only compartment yielded the weakest results (AUC 0.735 ± 0.097, sensitivity 0.485 ± 0.262), indicating that tumor morphology alone is insufficient for reliable metastatic risk prediction. Overall, these findings demonstrate that contextual tissue information, particularly from the non-tumor regions, plays a substantial role in determining metastatic potential and should be incorporated into predictive modeling.

**Figure 1.**
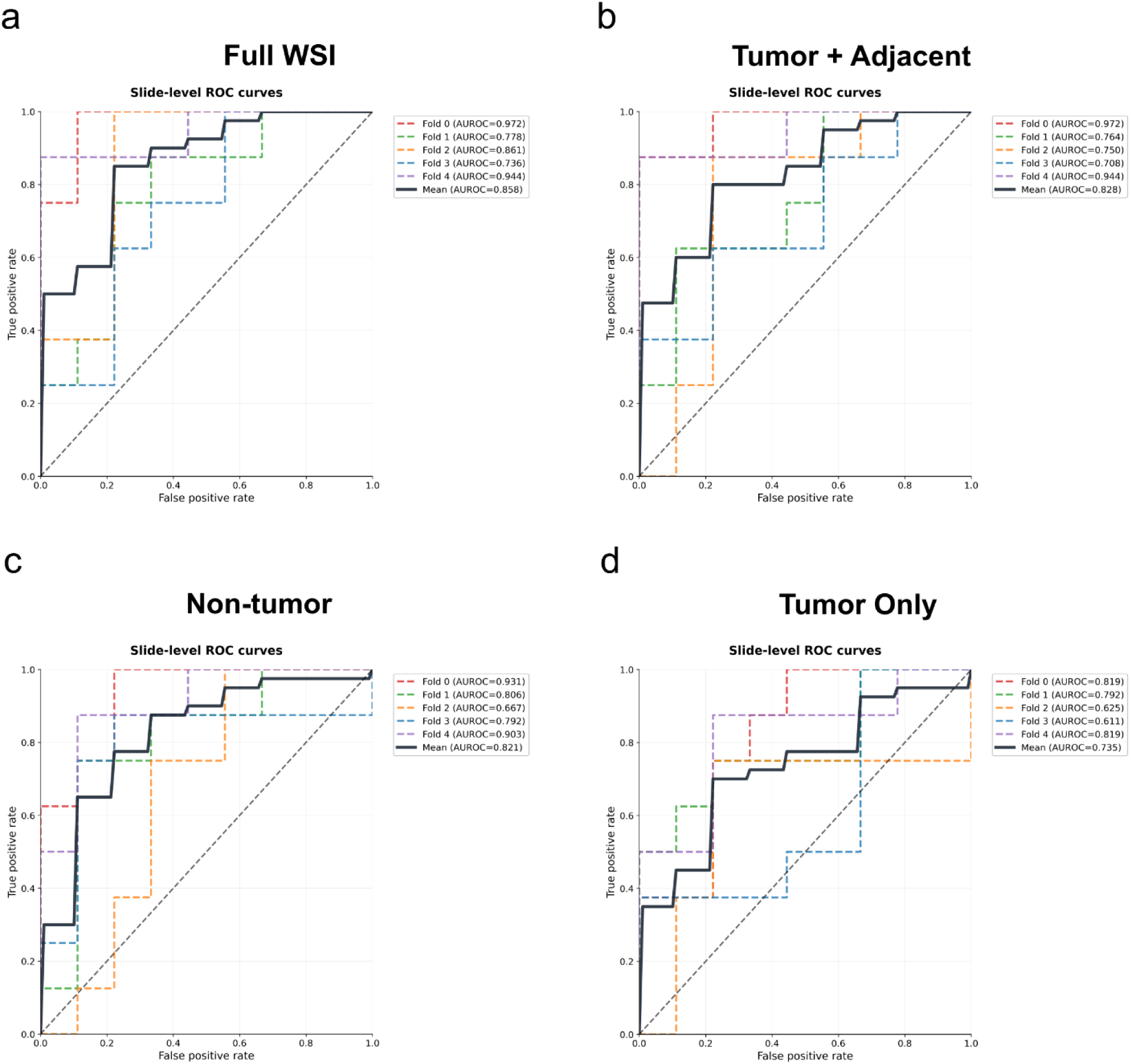
AUC curves for metastatic versus non-metastatic cutaneous squamous cell carcinoma classification across different tissue regions. Four tissue compartments were extracted from the same whole-slide images for analysis. (a): Full WSI. (b): Tumor tissue with adjacent non-tumor tissue. (c): Non-tumor region alone. (d): Tumor region alone. WSI: Whole-slide image; AUC: Area under the receiver operating characteristic curve; Adjacent area: 500 µm tissue area surrounding the tumor border.

**Table 1.** Performance metrics for metastatic versus non-metastatic cutaneous squamous cell carcinoma classification across different tissue regions. WSI, whole-slide image; AUC, area under the receiver operating characteristic curve; adjacent area, 500 μm tissue area surrounding the tumor border; F1 score, harmonic mean of precision and recall; Acc, classification accuracy.

| **Tissue Region** | **Test AUC** | **Sensitivity** | **Specificity** | **F1 Score** | **Test Acc** |
|---|---|---|---|---|---|
| Full WSI | 0.858 ± 0.102 | 0.775 ± 0.224 | 0.733 ± 0.127 | 0.735 ± 0.161 | 0.753 ± 0.113 |
| Tumor + Adjacent | 0.828 ± 0.119 | 0.800 ± 0.252 | 0.711 ± 0.211 | 0.744 ± 0.176 | 0.753 ± 0.138 |
| Non-Tumor | 0.821 ± 0.107 | 0.700 ± 0.064 | 0.800 ± 0.118 | 0.728 ± 0.041 | 0.753 ± 0.048 |
| Tumor Only | 0.735 ± 0.097 | 0.485 ± 0.262 | 0.822 ± 0.233 | 0.534 ± 0.210 | 0.659 ± 0.097 |

### AI-based tissue analysis enables identification of rapid metastatic CSCC from non-metastatic primary tumors

The second task focused on distinguishing rapid mCSCC from non-mCSCC cases, a clinically relevant distinction for identifying patients at highest risk of aggressive disease progression. In this analysis, 85 WSIs (58 non-mCSCC, 26 rapid mCSCC), with the same 70%/15%/15% training, validation, and test split while preserving class proportions, were used. The same test set used in the first classification task was also used in this analysis. In this setting, tumor with adjacent non-tumor tissue achieved the highest AUC across all compartments (0.882 ± 0.109, accuracy 0.785 ± 0.084, specificity 0.933 ± 0.099), supporting the hypothesis that the non-tumor microenvironment harbors morphological features critical for identifying rapidly progressing cases (Table 2 and Fig. 2). The non-tumor region alone yielded the highest sensitivity (0.600 ± 0.285) alongside a strong AUC (0.795 ± 0.127), further reinforcing the prognostic value of stromal and immune tissue compartments. Full WSI analysis demonstrated robust overall performance (AUC 0.796 ± 0.085, specificity 0.867 ± 0.048), while tumor-only classification again produced the weakest results (AUC 0.778 ± 0.118, sensitivity 0.400 ± 0.321), consistent with the pattern observed in the metastatic versus non-metastatic task.

**Figure 2.**
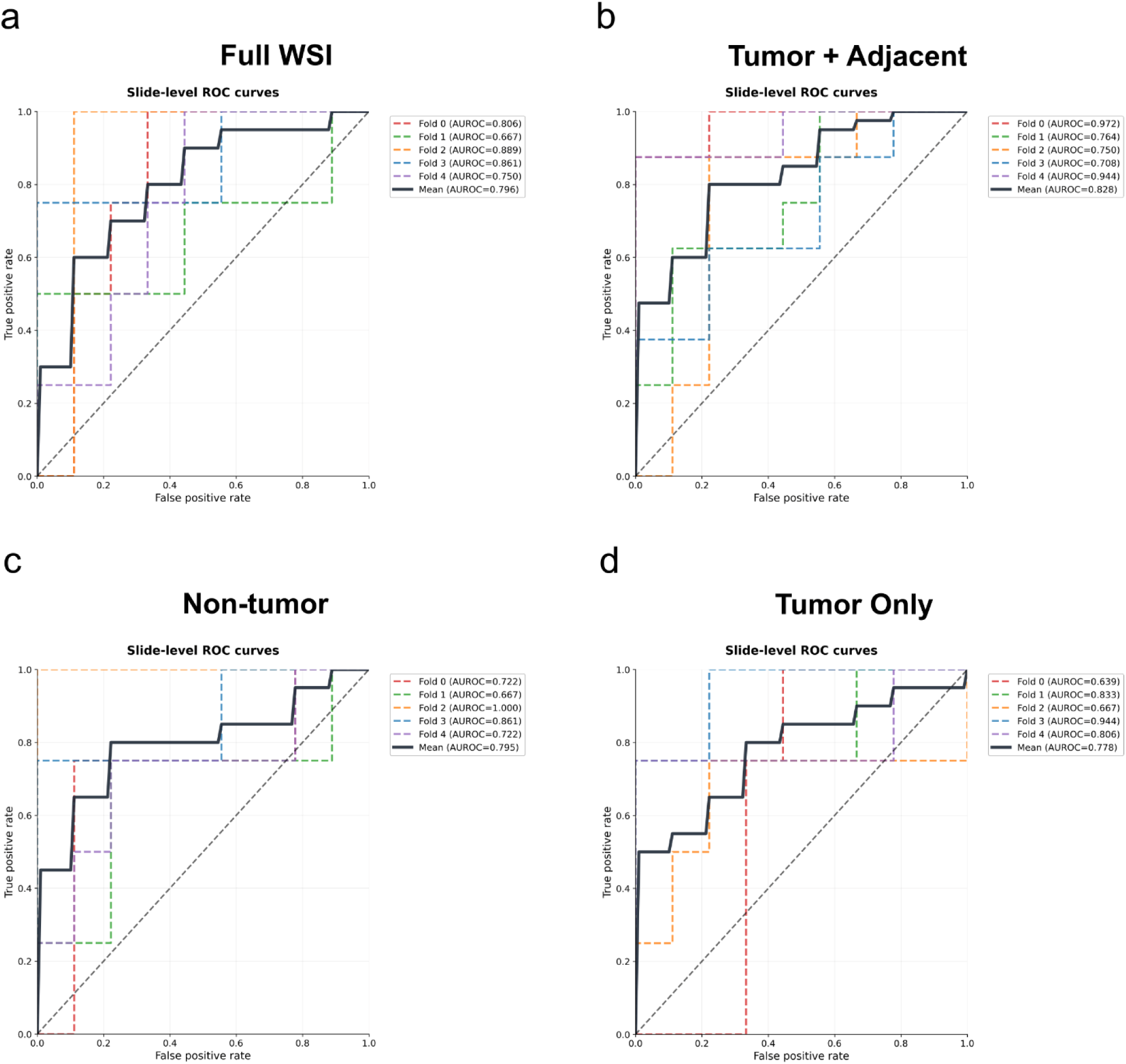
AUC curves for rapid metastatic versus non-metastatic cutaneous squamous cell carcinoma classification across different tissue regions. Four tissue compartments were extracted from the same whole-slide images for analysis. (a): Full WSI. (b): Tumor tissue with adjacent non-tumor tissue. (c): Non-tumor region alone. (d): Tumor region alone. WSI: Whole-slide image; AUC: Area under the receiver operating characteristic curve; Adjacent area: 500 µm tissue area surrounding the tumor border.

**Table 2.** Performance metrics for rapid metastatic versus non-metastatic cutaneous squamous cell carcinoma classification across different tissue regions. WSI, whole-slide image; AUC, area under the receiver operating characteristic curve; adjacent area, 500 μm tissue area surrounding the tumor border; F1 score, harmonic mean of precision and recall; Acc, classification accuracy.

| **Tissue Region** | **Test AUC** | **Sensitivity** | **Specificity** | **F1 Score** | **Test Acc** |
|---|---|---|---|---|---|
| Full WSI | 0.796 ± 0.085 | 0.550 ± 0.359 | 0.867 ± 0.048 | 0.542 ± 0.334 | 0.769 ± 0.128 |
| Tumor + Adjacent | 0.882 ± 0.109 | 0.450 ± 0.260 | 0.933 ± 0.099 | 0.531 ± 0.217 | 0.785 ± 0.084 |
| Non-Tumor | 0.795 ± 0.127 | 0.600 ± 0.285 | 0.889 ± 0.133 | 0.634 ± 0.253 | 0.800 ± 0.125 |
| Tumor Only | 0.778 ± 0.118 | 0.400 ± 0.321 | 0.893 ± 0.112 | 0.451 ± 0.329 | 0.738 ± 0.147 |

### AI-based image analysis distinguishes rapid metastatic CSCC from all other CSCC tumors

In the third task, we evaluated the models’ ability to distinguish rapid metastatic cases from non-rapid metastatic and non-metastatic cases. This formulation is clinically relevant for stratifying patients who may benefit from more intensive treatment or closer surveillance. The analysis comprised 112 WSIs (86 non-rapid CSCC, 26 rapid mCSCC), divided into training, validation, and test sets following the same 70/15/15 protocol. The same test set used in the first classification task was also used in this analysis. Full WSI analysis achieved the strongest performance (AUC 0.780 ± 0.155, accuracy 0.788 ± 0.096, specificity 0.846 ± 0.067), confirming that comprehensive slide-level features provide the most discriminative signal for separating rapid metastatic cases from the broader cohort (Table 3 and Fig. 3). Tumor with adjacent tissue yielded a comparable AUC (0.736 ± 0.203), while the non-tumor region alone produced moderate but notable performance (AUC 0.715 ± 0.120). Consistent with the previous two tasks, tumor-only classification resulted in the lowest AUC (0.694 ± 0.253) and sensitivity (0.500 ± 0.173), further reinforcing that isolated tumor morphology carries less predictive information than analyses incorporating the surrounding tumor microenvironment (TME).

**Figure 3.**
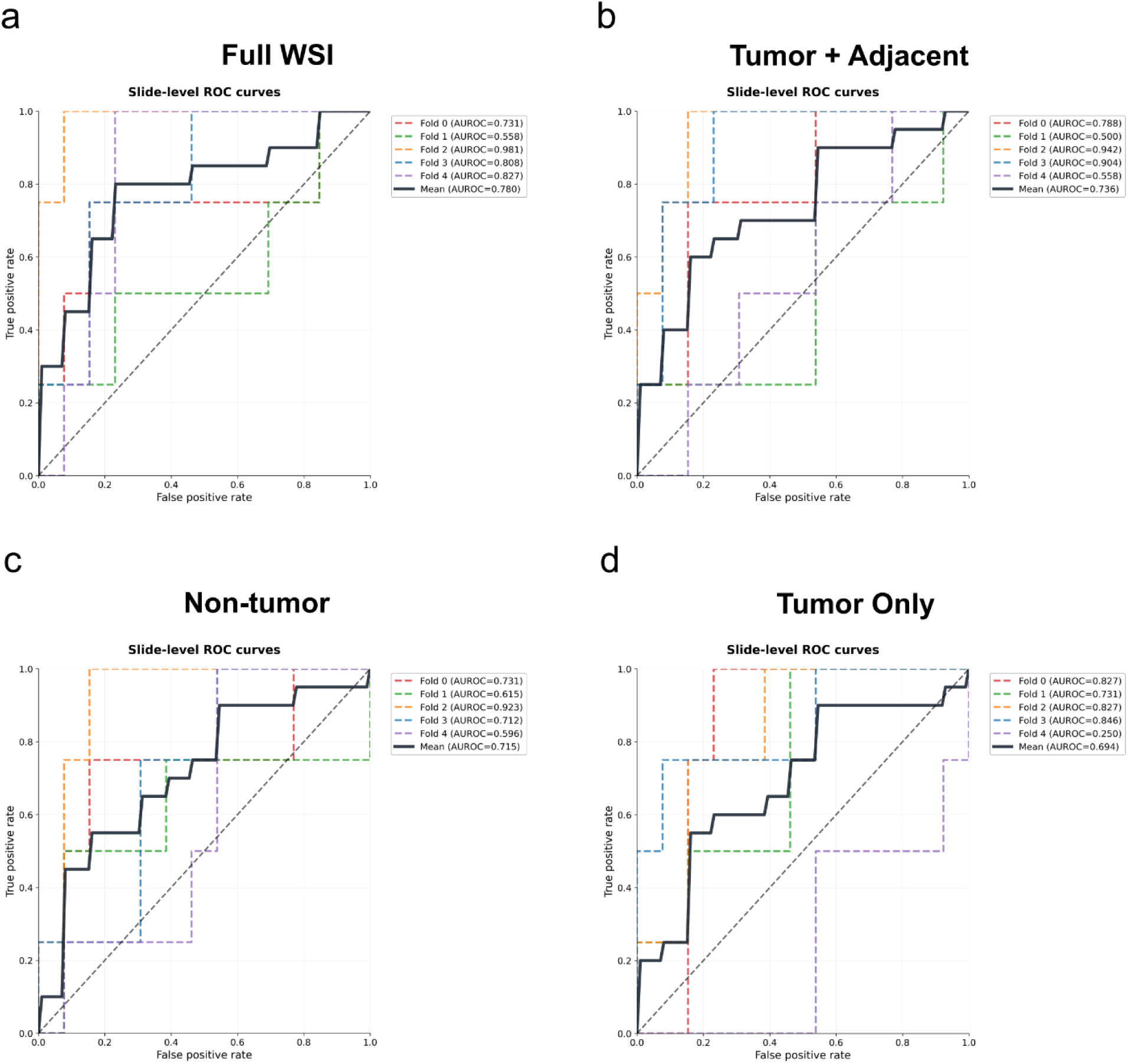
AUC curves for rapid metastatic versus all other cutaneous squamous cell carcinoma (non-rapid metastatic and non-metastatic cases combined) classification across different tissue regions. Four tissue compartments were extracted from the same whole-slide images for analysis. (a): Full WSI. (b): Tumor tissue with adjacent non-tumor tissue. (c): Non-tumor region alone. (d): Tumor region alone. WSI: Whole-slide image; AUC: Area under the receiver operating characteristic curve; Adjacent area: 500 µm tissue area surrounding the tumor border

**Table 3.** Performance metrics for rapid metastatic versus all others (non-rapid metastatic and non-metastatic combined) cutaneous squamous cell carcinoma classification across different tissue regions. WSI, whole-slide image; AUC, area under the receiver operating characteristic curve; adjacent area, 500 μm tissue area surrounding the tumor border; F1 score, harmonic mean of precision and recall; Acc, classification accuracy.

| **Tissue Region** | **Test AUC** | **Sensitivity** | **Specificity** | **F1 Score** | **Test Acc** |
|---|---|---|---|---|---|
| Full WSI | 0.780 ± 0.155 | 0.600 ± 0.287 | 0.846 ± 0.067 | 0.557 ± 0.236 | 0.788 ± 0.096 |
| Tumor + Adjacent | 0.736 ± 0.203 | 0.600 ± 0.212 | 0.751 ± 0.160 | 0.533 ± 0.228 | 0.729 ± 0.164 |
| Non-Tumor | 0.715 ± 0.120 | 0.600 ± 0.129 | 0.723 ± 0.188 | 0.500 ± 0.164 | 0.694 ± 0.153 |
| Tumor Only | 0.694 ± 0.253 | 0.500 ± 0.173 | 0.755 ± 0.193 | 0.446 ± 0.157 | 0.694 ± 0.144 |

### Distribution of attention across tissue regions

Attention heatmaps from six mCSCCs and nine non-mCSCCs were assessed for each model (Fig. 4). Attention was most often located mainly in stroma in both mCSCC and non-mCSCC for the full-WSI model, the model trained on tumor with adjacent tissue, and the nontumor-only model. For the tumor-only model, attention was most often located in both tumor and stroma (Fig. 4c). Only one heatmap showed attention mainly in tumor and it was generated by the tumor-only model for a non-mCSCC tumor.

**Figure 4.**
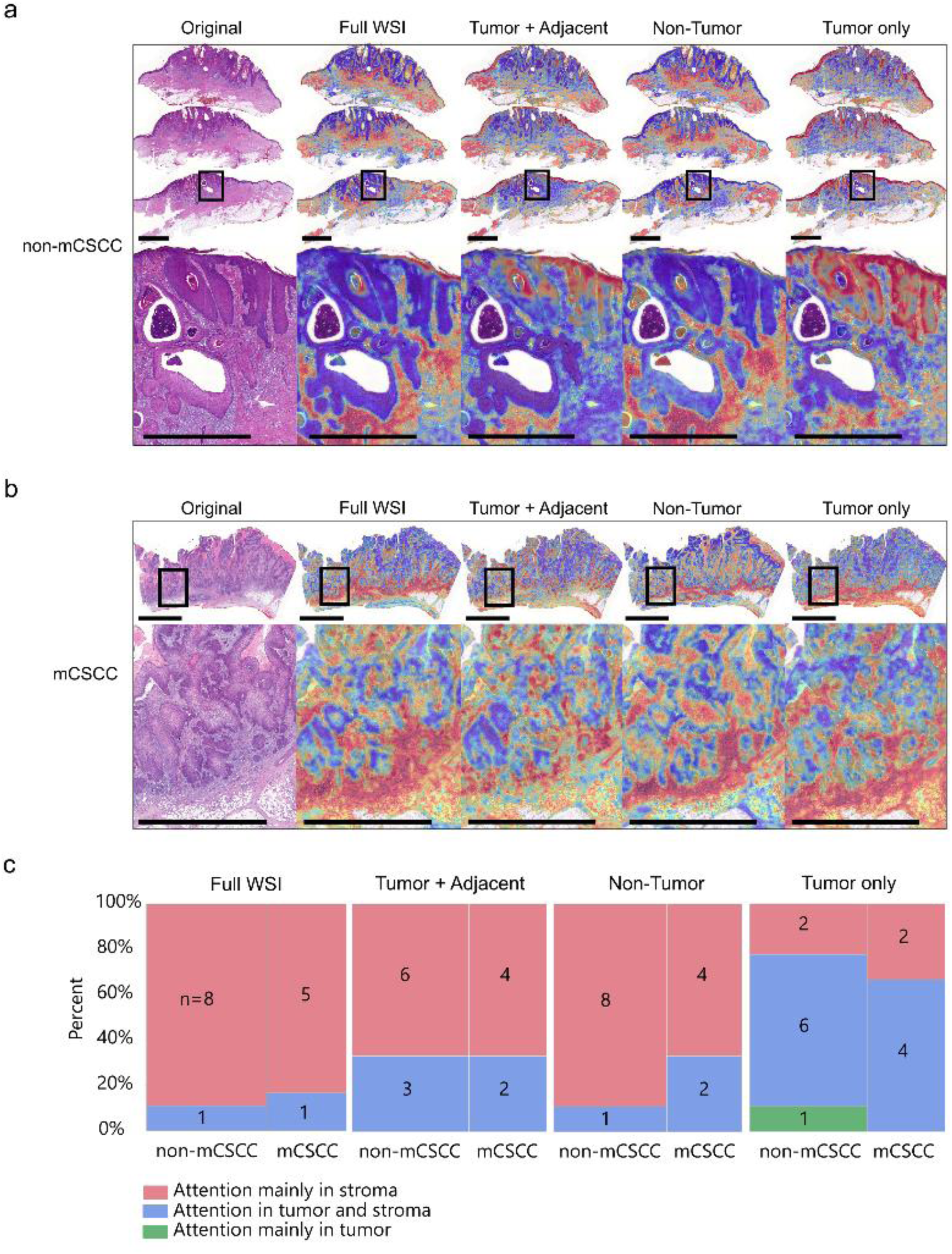
Distribution of attention across tissue regions in primary cutaneous squamous cell carcinoma (CSCC). (**a-b**): Representative H&E-stained whole-slide images and corresponding attention heatmaps from **(a)** non-mCSCC and **(b)** mCSCC. The four models were trained on the full WSI (2. panel from left), tumor plus adjacent nontumor tissue within 500 µm of the tumor boundary (middle panel), nontumor tissue only (2. panel from right), or tumor tissue only (1. panel from right). Each heatmap was classified by visual assessment of the overall distribution of attention across the entire WSI. Black boxes mark the regions enlarged in the lower panels. **(a)**: The full-WSI and nontumor-only heatmaps show attention mainly in stroma, whereas tumor-plus-adjacent and tumor-only heatmaps show attention in both tumor and stroma. Scale bars: 4 mm (upper panels) and 2 mm (lower panels) in **(a)** and 5 mm (upper panels) and 2.5 mm (lower panels) in **(b)**. **(c)**: Paired bars show the percentage of heatmaps in each attention category by model and metastatic status. Numbers within the bars indicate counts. Two mCSCCs WSIs were excluded from the heatmap analysis because they consisted almost entirely of tumor and contained very little stroma. CSCC, cutaneous squamous cell carcinoma. H&E, hematoxylin and eosin. mCSCC, metastatic CSCC. Non-mCSCC, nonmetastatic CSCC. WSI, whole-slide image.

### Tissue content and location of high-attention ROIs across four AI models in metastatic and non-metastatic CSCC

To characterize the tissue regions emphasized by the four models, high-attention ROIs were examined in 17 primary CSCCs, comprising eight mCSCCs and nine non-mCSCCs. In the full-WSI model, high-attention ROIs from mCSCCs were mostly located within the tumor containing tumor cells and TME stroma containing mostly immune cells and muscle cells. In non-mCSCCs, ROIs were mostly located in the TME epidermis, non-TME stroma and TME stroma, with suprabasal keratinocytes, collagen and stratum corneum as frequently observed content classes (Fig. 5a-b). In the model trained using tumor regions and adjacent tissue, high-attention ROIs from mCSCCs were mainly located in the non-TME epidermis, tumor and TME stroma, with and contained mostly suprabasal keratinocytes, collagen and tumor cells (Fig. 5c-d). In the model trained with tumor regions excluded, high-attention ROIs from mCSCCs were located in both TME and non-TME stroma and mainly contained immune cells. Collagen was also a common content class in non-mCSCCs (Fig. 5e-f). In the tumor-only model, prominent ROI locations included the non-TME epidermis and tumor regions, containing suprabasal keratinocytes and tumor cells, respectively (Fig. 5g-h). Across all four models, the proportion of high-attention ROIs classified as tumor cell did not exceed the combined proportion classified as stromal components. This pattern was consistent with the attention heatmaps shown earlier. ROI location and content distributions for correctly and incorrectly classified tumors are presented separately in Supplementary Figures S5 and S6.

**Figure 5.**
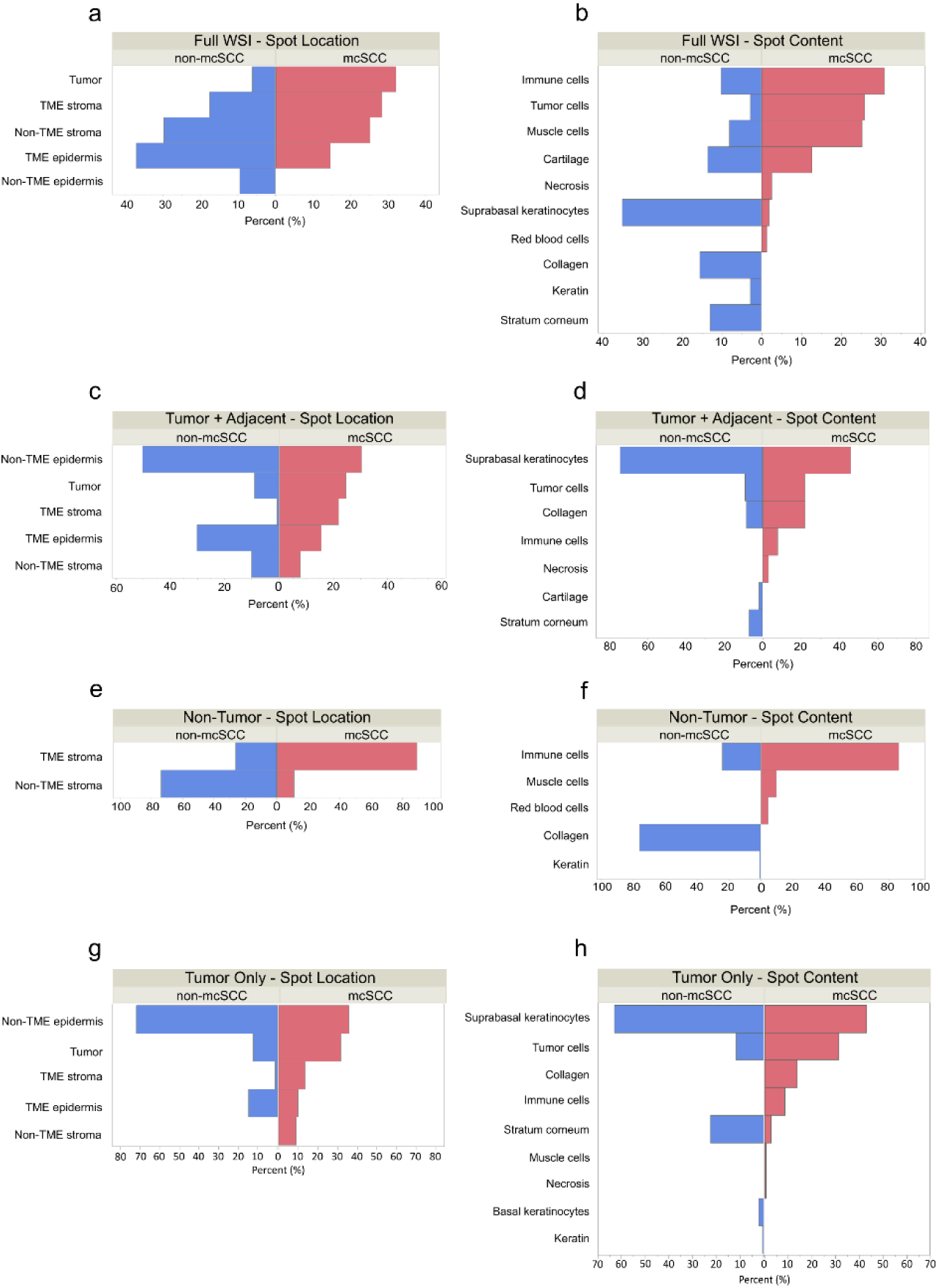
Tissue content and location of high-attention ROIs across four AI models in metastatic and non-metastatic CSCC. The 20 highest-attention patches per tumor and model were selected from 17 primary CSCCs (eight mCSCCs, nine non-mCSCCs). Retained ROIs were classified by tissue content and location, including correctly and incorrectly classified tumors. **(a-b):** Full-WSI model (n=307 ROIs). **(c-d):** Tumor-plus-adjacent-tissue model (n=311). **(e-f):** Nontumor model (n=338). **(g-h):** Tumor-only model (n=332). Panels show ROI location followed by content. Percentages use retained ROIs within each model and actual metastatic status group as denominators. TME categories denote tissue within 500 µm margin outside the annotated tumor boundary; non-TME categories denote tissue beyond this margin. The tumor-plus-adjacent-tissue model included the tumor and this same 500 µm margin around the tumor.

### AI-predicted metastatic risk improved risk stratification beyond the conventional model in metastatic CSCC

To examine whether established histopathological parameters could outperform the AI model in predicting metastatic risk and assess predictive performance of AI model, logistic regression analyses were conducted and AUC values calculated for each variable, alongside evaluation of the AI model (Table 4). The AI model achieved AUC of 0.741 with an odds ratio (OR) of 8.52. Among individual clinicopathological factors, Clark’s level demonstrated a higher OR (31.5) and AUC (0.824) compared to AI-prediction. In addition, AJCC-8 produced slightly higher AUC value (0.785) compared to AI-derived prediction. We then assessed whether AI-based classification of CSCC tumors as metastatic could function as an independent variable within a multifactorial risk factor model (RFM) and thereby enhance clinical risk stratification. As a reference, a conventional RFM consisting of tumor diameter ≥30 mm and Clark’s level 5 yielded an AUC of 0.822, exceeding AI-prediction, AJCC-8 and BWH staging systems. When AI-based metastatic prediction was combined with AJCC-8 stage, the AUC increased further to 0.854 with odd ratios 22.50 with one risk factor and 96.00 with two risk factors, outperforming conventional RFM (Table 4).

**Table 4.** Risk factor models combining conventional clinicopathological parameters and artificial intelligence-derived prediction of metastatic risk to evaluate the prognostic performance of the artificial intelligence model in cutaneous squamous cell carcinoma. AI, artificial intelligence; CSCC, cutaneous squamous cell carcinoma; mCSCC, metastatic CSCC; non-mCSCC, non-metastatic CSCC; OR, odds ratio; CI, confidence interval; AUC, area under the receiver operating characteristic curve; AJCC-8, American Joint Committee on Cancer, 8th edition; BWH, Brigham and Women’s Hospital staging system; RFM, risk factor model. *P* values < 0.05 were considered statistically significant and are indicated by an asterisk (*).

| **Logistic Regression Analysis** | **Included in analyses** |  | **Metastatic Risk<br>by Variable** |  |  |  |
| **of Metastatic Risk** | **mCSCC, n/N (%)** | **Non-mCSCC, n/N (%)** | **Unadjusted OR (95% CI)** | **p value** | **AUC** | **p value** |
|---|---|---|---|---|---|---|
| **Gender** |  |  |  |  | 0.621 | 0.0411* |
| Female | 5/29 (17.2) | 12/29 (41.4) | Ref. |  |  |  |
| Male | 24/29 (82.8) | 17/29 (58.6) | 3.39 (1.05-12.34) | 0.0411* |  |  |
| **Histological grade** |  |  |  |  | 0.680 | 0.0297* |
| 1 | 6/29 (20.7) | 15/28 (53.6) | Ref. |  |  |  |
| 2 | 14/29 (48.3) | 9/28 (32.1) | 3.89 (1.14-14.62) | 0.0299* |  |  |
| 3 | 9/29 (31.0) | 4/28 (14.3) | 5.62 (1.32-28.26) | 0.0192* |  |  |
| **Diameter** |  |  |  |  | 0.662 | 0.0074* |
| <30 mm | 14/26 (53.9) | 25/29 (86.2) | Ref. |  |  |  |
| ≥30 mm | 12/26 (46.1) | 4/29 (13.8) | 5.36 (1.55-22.18) | 0.0074* |  |  |
| **Clark’s level** |  |  |  |  | 0.824 | <0.0001* |
| 2-4 | 2/26 (7.7) | 21/29 (72.4) | Ref. |  |  |  |
| 5 | 24/26 (92.7) | 8/29 (27.6) | 31.50 (7.21-227.08) | <0.0001* |  |  |
| **Invasion beyond fat** |  |  |  |  | 0.674 | 0.0064* |
| No | 12/27 (44.4) | 23/29 (79.3) | Ref. |  |  |  |
| Yes | 15/27 (55.6) | 6/29 (20.7) | 4.79 (1.54-16.56) | 0.0064* |  |  |
| **Tumor staging** |  |  |  |  |  |  |
| AJCC-8 |  |  |  |  | 0.785 | <0.0001* |
| T1-T2 | 6/27 (22.2) | 23/29 (79.3) | Ref. |  |  |  |
| T3-T4a-T4b | 21/27 (77.8) | 6/29 (20.7) | 13.42 (4.00-52.65) | <0.0001* |  |  |
| BWH |  |  |  |  | 0.730 | 0.0003* |
| T1 | 4/27 (14.8) | 17/28 (60.7) | Ref. |  |  |  |
| T2a-T2b-T3 | 23/27 (85.2) | 11/28 (39.3) | 8.89 (2.60-36.95) | 0.0003* |  |  |
| **Conventional-RFM**<br>Clark(5)+Dia(≥30) |  |  |  |  | 0.822 | <0.0001* |
| Zero risk factors | 2/23 (8.7) | 21/29 (72.4) | Ref. |  |  |  |
| One risk factor | 11/23 (47.8) | 4/29 (13.8) | 28.88 (5.40-244.04) | <0.0001* |  |  |
| Two risk factors | 10/23 (43.5) | 4/29 (13.8) | 26.25 (4.85-223.27) | <0.0001* |  |  |
| **Prediction by AI** |  |  |  |  | 0.741 | 0.0002* |
| Non-metastatic | 6/29 (20.7) | 20/29 (69.0) | Ref. |  |  |  |
| Metastatic | 23/29 (79.3) | 9/29 (31.0) | 8.52 (2.72-30.26) | 0.0002* |  |  |
| **AI(met) + Clark(5)** |  |  |  |  | 0.794 | <0.0001* |
| Zero or one risk factors | 8/26 (30.8) | 26/29 (89.7) | Ref. |  |  |  |
| Two risk factors | 18/26 (69.2) | 3/29 (10.3) | 19.50 (5.09-100.34) | <0.0001* |  |  |
| **AI(met) + AJCC-8(T3-T4a-T4b)** |  |  |  |  | 0.854 | <0.0001* |
| Zero risk factors | 1/27 (3.7) | 18/29 (62.1) | Ref. |  |  |  |
| One risk factor | 10/27 (37.0) | 8/29 (27.6) | 22.50 (3.46-450.11) | 0.0004* |  |  |
| Two risk factors | 16/27 (59.3) | 3/29 (10.3) | 96.00 (12.98-2116.28) | <0.0001* |  |  |

### AI-predicted metastatic risk combined with conventional prognostic factors is associated with poor outcome in CSCC

Survival analyses were conducted combining AI-based metastasis prediction with clinical parameters to evaluate whether AI-based models could distinguish patients with poor prognosis from those with more favorable outcomes. Overall survival analysis incorporating AI-predicted metastatic risk together with AJCC-8 T-stage or Clark classification successfully identified the subgroup of patients with the worst prognosis (Fig. 6a-b). In addition, overall survival analyses of AI-predicted metastatic risk alone predicted poor prognosis. Its prognostic value was lower than of observed metastatic status, which, however, is not always known at the time of primary tumor diagnosis (Fig. 6c-d). These findings support the potential of AI-based tools to improve prognostic assessment of CSCC patients.

**Figure 6.**
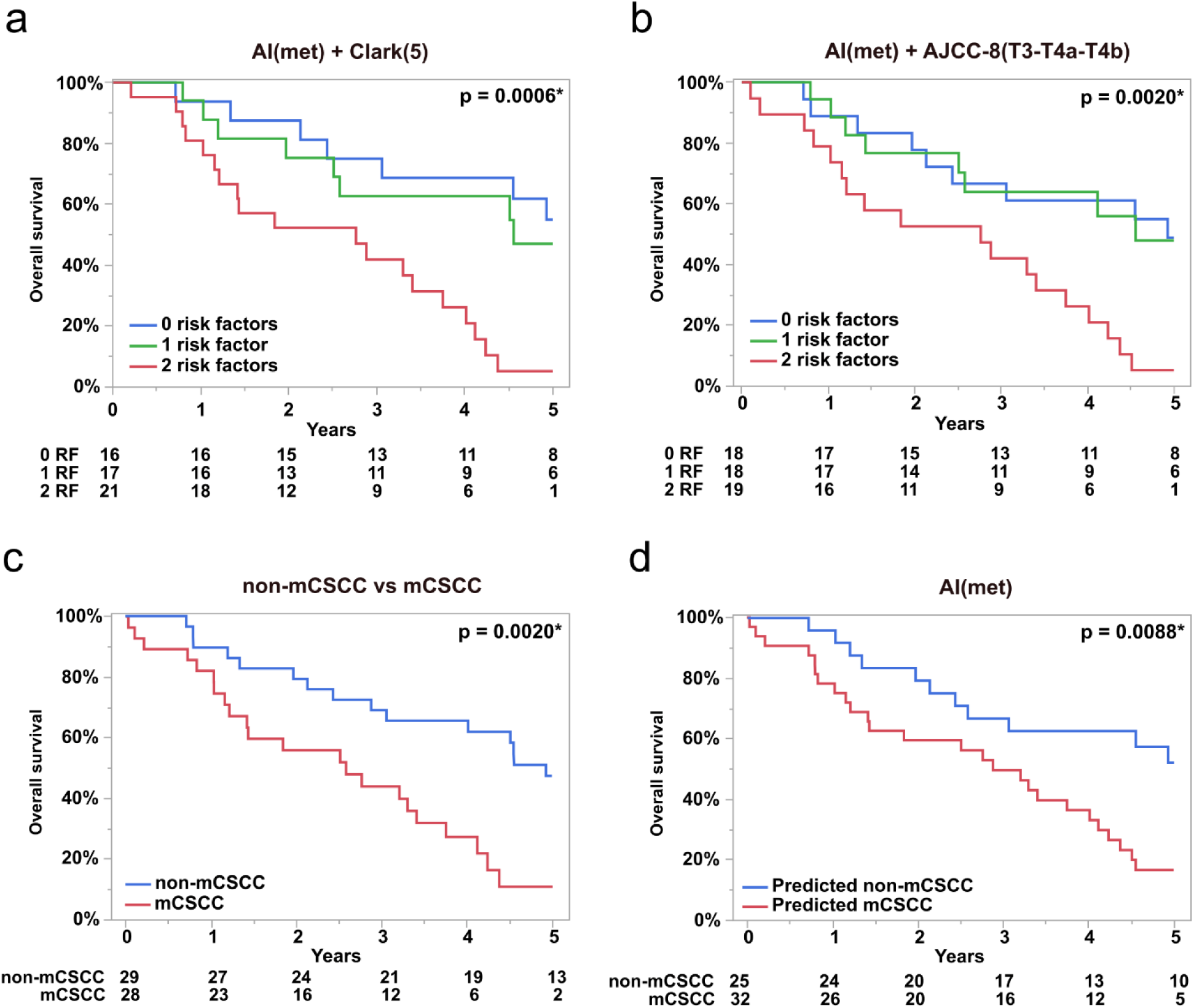
Overall survival from primary tumor diagnosis according to different artificial intelligence-based risk factor models in patients with cutaneous squamous cell carcinoma. (a): Overall survival for the RFM combining AI-based metastasis prediction (AI (met)) with Clark level 5 (Clark (5)), stratified into three risk factor (RF) groups. **(b):** Overall survival for the RFM combining AI-based metastasis prediction with American Joint Committee on Cancer 8th edition T-stage classification (AJCC-8(T3-T4a-T4b)). **(c):** Overall survival analysis comparing patients with non-metastatic (non-mCSCC) and metastatic CSCC (mCSCC). **(d):** Overall survival based on AI-predicted metastatic risk. Numbers at risk are shown below each panel.

**Figure 7.**
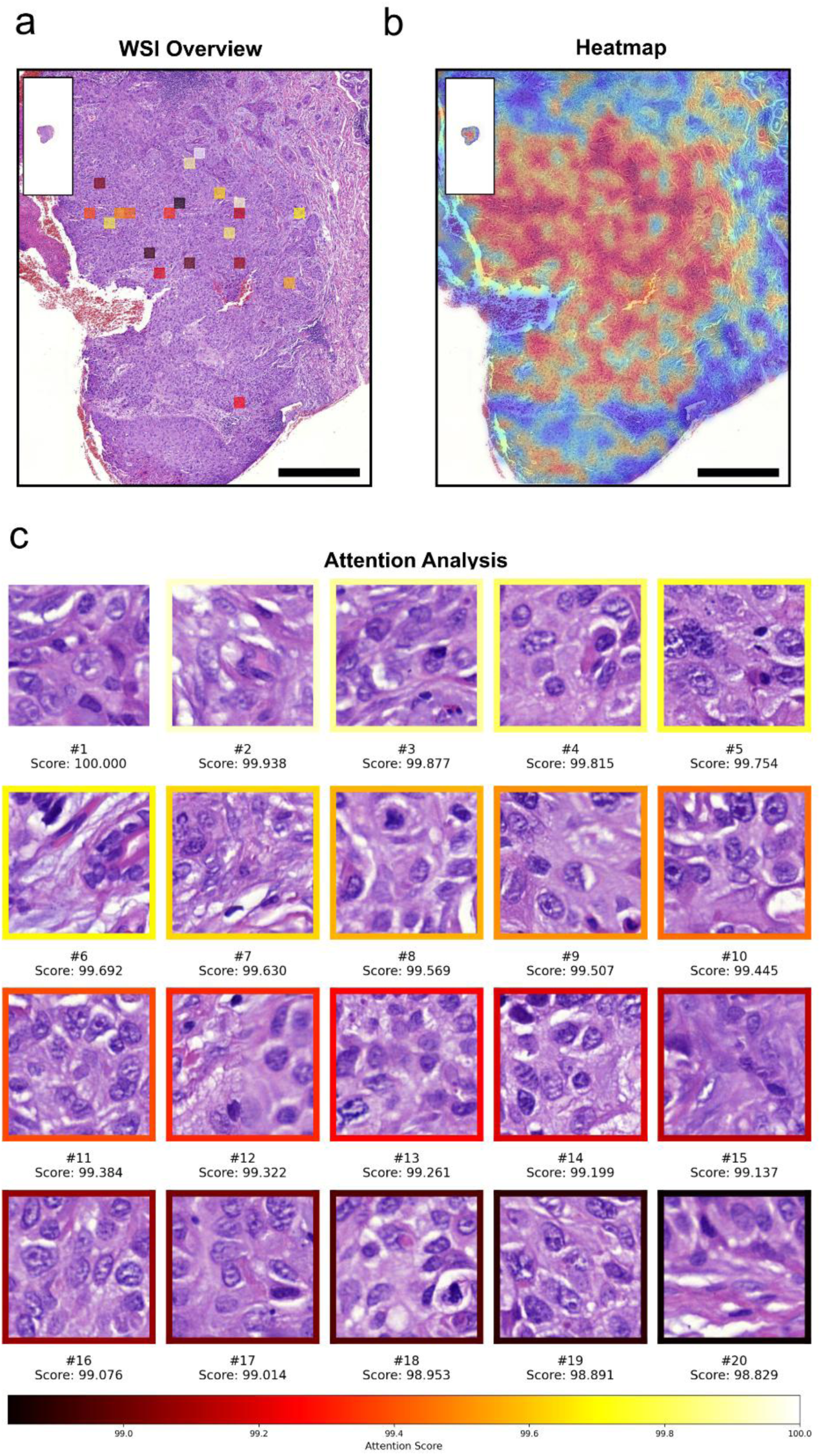
Visualization of attention analysis. (**a-b**): Whole-slide HE-stained histopathology images were analyzed using an AI model that generated attention-based heatmaps and regions of interest (ROIs) indicative of metastatic risk in cutaneous squamous cell carcinoma. **(c):** The twenty AI-derived ROIs with the highest prognostic relevance identified by the attention analysis.

**Figure 8.**
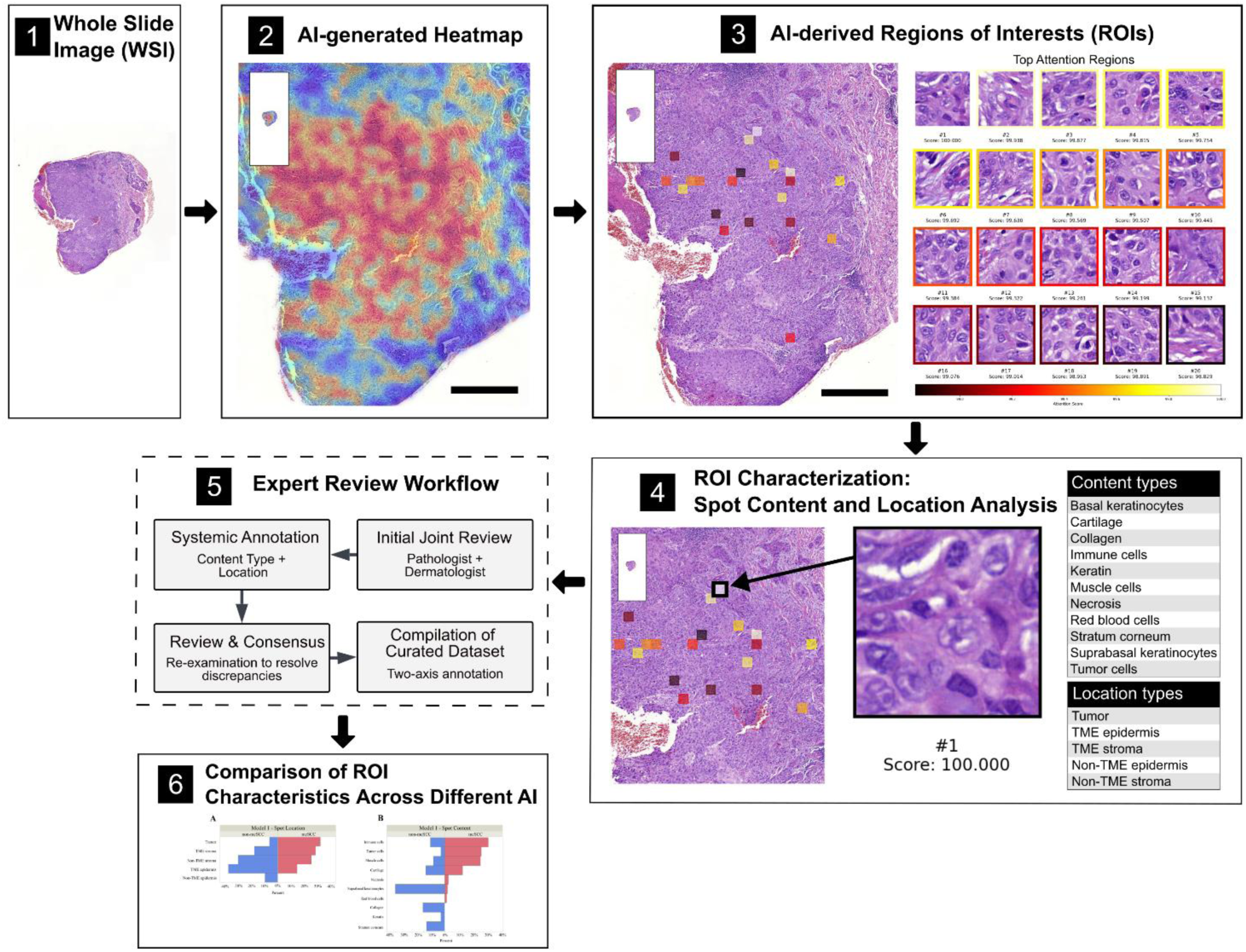
Workflow for artificial intelligence-assisted identification of prognostically relevant regions in cutaneous squamous cell carcinoma. Whole-slide images (WSIs) were first analyzed using an AI model to identify regions of interest (ROIs) with potential prognostic relevance. These AI-derived regions were then reviewed by a dermatologist and confirmed by a pathologist to characterize cellular and tissue-level features. The resulting dataset was compiled and used for downstream quantitative analysis and graphical visualization.

## DISCUSSION

Predicting metastatic risk in CSCC remains challenging in clinical practice, as existing staging systems have demonstrated only moderate predictive performance and conventional risk factors do not fully account for which individual primary tumors will metastasize^4,15^. More recently, the 40-gene expression profile (40-GEP) assay was validated for identifying patients with CSCC at high risk for metastasis^16^. Its integration into existing risk-classification systems has been proposed to improve the accuracy of metastatic risk stratification in CSCC^17–19^. However, the clinical utility of this assay has been questioned due to potential biases in the underlying datasets and uncertainties regarding gene selection and model development^20^. Moreover, expression-based risk assessment requires molecular analysis, in addition to routine histopathological assessment.

Histopathologic tissue samples contain complex morphological information that may not be fully captured by routine assessments. AI-based image analysis can simultaneously evaluate large numbers of features and may identify subtle patterns associated with tumor aggressiveness and metastatic potential^21^. Previous studies have shown that AI models can identify image-derived features associated with metastatic risk in CSCC, suggesting that AI could complement traditional pathologist-based evaluation^6,22^. In addition, the use of foundation models in computational pathology provides pretrained feature representations that can be applied to downstream tasks, although performance varies across models and applications^9,23^. A recent study showed that AI-based WSI analysis combined with foundation model derived feature extraction achieved strong performance in predicting metastatic risk in primary melanoma highlighting the potential of this approach for early metastatic risk stratification^23,24^.

Our previous study demonstrated the feasibility of distinguishing rapid metastatic CSCCs from non-metastatic tumors using a ResNet-based approach^6^. The present study extends this work by distinguishing metastatic from non-metastatic primary CSCCs, and rapidly metastasizing tumors from all other primary tumors, including non-rapid metastatic and non-metastatic CSCCs. Rapidly metastasizing tumors were also distinguished from non-metastatic tumors. In addition, we examined how the tissue configuration used for training affects classification performance and assessed both whole-slide attention heatmaps and the morphology of high-attention ROIs.

In this study, AI-based WSI analysis of H&E-stained histopathological samples demonstrated an AUC of 0.858 for distinguishing metastatic from non-metastatic primary tumors in the held-out test set. Classification performance varied according to the tissue configuration used for training. All models were evaluated using full WSIs, including those trained exclusively on tumor or nontumor tissue. The best performance was achieved with the model trained on full WSIs, suggesting that the inclusion of both tumor and surrounding tissue during training may improve the assessment of metastatic risk.

Visual assessment of attention heatmaps showed that attention was most often located mainly in stroma for the full-WSI, tumor-plus-adjacent-tissue, and nontumor-only models in both mCSCC and non-mCSCC. For the tumor-only model, attention was most often distributed across both tumor and stroma. These assessments described overall distribution of attention across each WSI, while the ROI analysis characterized the tissue content and location of individual high-attention patches. These findings suggest that the surrounding stroma warrants further investigation as a source of image-derived predictive information in CSCC. This observation is consistent with our recent findings showing that specific markers of stromal cancer-associated fibroblasts and macrophages within the TME are associated with metastatic risk and poor prognosis in CSCC^25–28^.

In colorectal cancer, AI-based analysis of distinct nuclear populations within the TME has been used to characterize immune status, with computationally derived features associated with patient survival^29^. These findings suggest that AI-assisted assessment of the TME may provide information relevant to prognostic assessment^13^. Although attention weights do not directly quantify the contribution of individual regions to metastatic risk prediction^12^, our analyses identified the cell populations and histological structures emphasized by the modes, providing new insights into the morphological basis of AI-assisted metastatic risk assessment in CSCC.

Combining AI predictions with AJCC-8 T stage improved metastatic risk stratification compared with staging alone. Survival analyses showed that combining AI-predicted metastasis risk with Clark class or AJCC-8 T-stage identified patients with poorer overall survival when both risk factors were present. In contrast, no significant survival difference was detected between patients with one risk factor and those with none. If validated in independent cohorts, these combined risk models could support treatment planning and patient follow-up from the time of primary tumor diagnosis.

In summary, our study provides an exploratory proof-of-concept for using AI, a pathology foundation model and ABMIL to stratify metastatic risk and prognosis in CSCC, while characterizing the tissue regions emphasized by the models. Further studies involving larger cohorts, and external validation are needed to establish the robustness and generalizability of these findings. In this regard, nested case-control cohorts may also be valuable for validating new AI models for predicting metastasis risk in primary CSCC^30,31^.

## Acknowledgements

The authors thank the staff at Auria Biobank at the University of Turku.

## Data availability

The datasets generated and analyzed during the current study are not publicly available due to patient confidentiality and restrictions imposed by the ethical approval under which the data were collected.

## Ethical approval statement

The study was approved by The Ethics Committee of the Hospital District of Southwest Finland (187/2006) and Auria Biobank’s Scientific Steering Committee (AB15-9721). The research was carried out according to the Declaration of Helsinki. Registry study approval for collection and use of clinicopathological data was obtained from the Turku University Hospital Clinical Research Centre (18.11.2018; TO5/042/18). Informed consent was obtained from all subjects involved in the study.

**SUPPORTING INFORMATION, see separate file.**

