## Supplemental File for "Foundation model-based whole-slide image analysis in prediction of metastatic risk and clinical outcomes in cutaneous squamous cell carcinoma"



**Appendix S1. Materials and Methods**

**Appendix S2. References**

**Supplementary Table S1. Data characteristics of the whole-slide image cohort.**

**Supplementary Figure S1. Workflow for artificial intelligence-based classification of whole-slide images (WSI).**

**Supplementary Figure S2. Representative attention heatmaps illustrating the categories used to characterize the distribution of attention.**

**Supplementary Figure S3. Representative examples of different spot location classes with most predictive regions of interest.**

**Supplementary Figure S4. Representative examples of different spot content classes with most predictive regions of interest.**

**Supplementary Figure S5. Tissue content and location of high-attention ROIs from correctly classified CSCCs across four AI models.**

**Supplementary Figure S6. Tissue content and location of high-attention ROIs from incorrectly classified CSCCs across four AI models.**

### MATERIALS AND METHODS

#### Ethical approval statement

The study was approved by The Ethics Committee of the Hospital District of Southwest Finland (187/2006) and Auria Biobank’s Scientific Steering Committee (AB15-9721). The research was carried out according to the Declaration of Helsinki. Registry study approval for collection and use of clinicopathological data was obtained from the Turku University Hospital Clinical Research Centre (18.11.2018; TO5/042/18). Informed consent was obtained from all subjects involved in the study.

#### Computational framework

The computational framework comprised two main stages: patch-level feature extraction and slide-level classification. For feature extraction, each WSI was divided into non-overlapping $256 \times 256$ patches. Each patch was encoded using UNI2[1], a pathology-specific foundation model based on the ViT-H/14 architecture and pretrained on approximately 350,000 WSIs by the Mahmood Lab. UNI2 generated a 1536-dimensional feature vector for each patch, representing morphological and contextual tissue characteristics. For slide-level classification, we used attention-based multiple instance learning (ABMIL)[2]. ABMIL formulates classification as a weakly supervised learning task in which only slide-level labels are required during training, without pixel- or patch-level class labels. A trainable attention mechanism assigns weights to individual patch embeddings during model training. The weighted patch embeddings are then aggregated to generate a slide-level representation for classification. The learned attention weights were additionally used to generate attention maps, enabling visualization of the spatial distribution of patch-level attention weights. The overall computational workflow is shown in Figure S1.

#### AI-based image analysis

To evaluate the predictive capability of the proposed framework, we designed a systematic analysis comprising three classification tasks across four tissue compartments extracted from the same WSIs. The four regions include the full WSI, the tumor together with its adjacent non-tumor tissue, the non-tumor region alone, and the tumor region alone. Adjacent tissue was defined as a 500 μm margin outside the annotated tumor boundary. The non-tumor region included all tissue outside the annotated tumor, including this margin. For each tissue compartment, we performed three binary classification tasks: (1) metastatic (n=54) versus non-metastatic (n=58), (2) rapid metastatic (n=26) versus non-metastatic (n= 58), and (3) rapid metastatic (n=26) versus all others (n=86), where the latter group combines non-rapid metastatic and non-metastatic cases. A separate model was trained for each tissue configuration and classification task. During evaluation, each model received the full WSI, regardless of the tissue configuration used for training. This experimental design allowed us to assess how the tissue configuration used for trained affected classification performance when model were evaluated using the full WSI. The dataset was divided into training, validation, and test sets using a 70%/15%/15% split. The test set for the mCSCC versus non-mCSCC task comprised

17 tumors: eight mCSCCs and nine non-mCSCCs. The workflow for this classification task is shown in Figure S1.

#### Assessment of attention heatmaps

Attention heatmaps were assessed for the mCSCC versus non-mCSCC task. Each of the four models received the full WSI during evaluation, regardless of the tissue configuration used for training. A dermatologist visually reviewed and characterized each heatmap, results were reviewed by a pathologist. The reviewer knew which model had generated each heatmap and was blinded to metastatic status and model predictions. Heatmaps were classified as showing attention mainly in tumor, in both tumor and stroma, or mainly in stroma (Fig. S2). The mixed category was assigned when areas of high attention appeared approximately equally distributed between tumor and stroma. Two mCSCC WSIs were excluded from the heatmap analysis for all four models because visual review showed very little stromal tissue compared to tumor tissue. All heatmaps from the remaining WSIs were included, regardless of prediction accuracy. The numbers and percentages in each category were summarized by model and metastatic status (Fig. 4).

#### Morphological assessment of AI-selected ROIs

Morphological assessment was performed for the mCSCC versus non-mCSCC task using 17 test tumors, comprising eight mCSCCs and nine non-mCSCCs. For each tumor, the 20 patches with the highest attention weights were selected separately from the full-WSI, tumor-plus-adjacent-tissue, nontumor, and tumor-only models. Selection was independent of the predicted class and prediction accuracy. Each model contributed 340 ROIs, yielding 1 360 ROIs before exclusion. ROIs were excluded if they were blurred or lacked identifiable tissue content. The numbers retained for the full-WSI, tumor-plus-adjacent-tissue, nontumor, and tumor-only models were 307, 311, 338, 332, respectively. ROIs from both correctly and incorrectly classified tumors were included to examine the tissue regions emphasized by the models regardless of prediction accuracy (Fig. 5). Following an initial joint review by a dermatologist and a pathologist, the dermatologist classified all retained ROIs according to tissue content and location, and uncertain cases were reviewed together with the pathologist. Classes were developed during review, and all ROIs were checked against the final criteria. Content and location were assigned according to the largest area fraction. Five location classes were used: Tumor, TME epidermis, TME stroma, non-TME epidermis, and non-TME stroma (Fig. S3). TME categories referred to tissue within a 500 µm margin outside the annotated tumor boundary; non-TME categories referred to tissue beyond this margin. Comparable margins have been used in previous studies[3-6]. Eleven content classes were used: basal keratinocytes, cartilage, collagen, immune cells, keratin, muscle cells, necrosis, red blood cells, stratum corneum, suprabasal keratinocytes, and tumor cells (Fig. S4). Keratin denoted deposits such as keratin pearls, distinct from the epidermal stratum corneum. Muscle cells included smooth and striated muscle. For each model, the percentage of ROIs in each class was calculated separately for mCSCC and non-mCSCCs by dividing the number of ROIs in that class by the total number of retained ROIs in the group and multiplying by 100. The same calculation was performed separately for correctly and incorrectly classified tumors. For the full-WSI, tumor-plus-adjacent-tissue, nontumor, and tumor-only models, the numbers of retained ROIs from correctly tumors were 287, 257, 279, and 255, respectively (Fig. S5). The corresponding number from incorrectly classified tumors were 20, 54, 59, and 77 (Fig. S6).

##### Risk factor models

AI(met) was defined as tumors classified as metastatic by the AI algorithm. These classifications were obtained by fourfold cross-validation across the full cohort, with each tumor classified by a model trained without that tumor. These predictions were generated separately from the 70/15/15 split used for model performance evaluation. The AI-integrated models were defined as AI(met) + Clark(5) and AI(met) + AJCC-8(T3–T4a–T4b). Clark (5) indicates tumors that were classified as Clark level V by a pathologist. AJCC-8 (T3–T4a–T4b) refers to tumors staged according to the 8th edition of the American Joint Committee on Cancer (AJCC) staging system and categorized as T3, T4a, or T4b. The previously published conventional RFM was used as the reference for comparison[7]. For each risk model, numerical results including p-values, OR, 95 percent confidence intervals (CIs), AUC values, and overall model p-values are presented in Table 4.

##### Statistical analysis

Statistical analyses were performed using JMP® Student Edition 19 (JMP Statistical Discovery LLC, Cary, NC, USA). Univariate and multivariable logistic regression analyses were used to evaluate the risk factor models. Whole model tests, ORs, 95% CIs, and AUC values were calculated. Kaplan-Meier survival analyses were performed to assess overall survival. Overall survival was measured from primary tumor diagnosis to death from any cause. Patients alive at the end of the five-year follow-up were censored at that time. Statistical significance between survival curves was evaluated using the log-rank test. Numbers at risk were provided for survival analyses. ROI and attention-attention heatmap classification were summarized as counts and percentages by model and metastatic status. P-values of $< 0.05$ were considered statistically significant.

#### Artificial intelligence disclosure

During the preparation of this work, the authors used GPT-5.4, GPT-6.2 and GPT-6.3 (OpenAI, San Francisco, CA) to revise the language of some paragraphs during the final editing of the manuscript. After using this tool/service, the authors reviewed and edited the content as needed and take full responsibility for the content of the publication. In addition to conventional literature databases and search tools, AI-assisted tools, including OpenEvidence (OpenEvidence Inc., Miami, FL, USA) and Scite AI (Scite Inc., Brooklyn, NY, USA), were used to search relevant scientific literature and publications. All suggested articles, references, and interpretations were independently reviewed, verified, and selected by the authors using original source materials. No AI-generated content was used as a primary source of scientific evidence, and all final interpretations, conclusions, and citations are the sole responsibility of the authors.

#### Author contributions

Conceptualization: LN, VMK, PRu, Pri; Funding acquisition: VMK, PRu, PRi ; Investigation: LH, SS, JH, VMK, PRu, PRi; Methodology: LH, SS, JSK, LN, VMK, PRu, PRi; Data curation: LH, SS, LH, JH, JSK, PRi; Supervision: LN, VMK, PRu, PRi; Visualization: LH, SS; Writing—original draft preparation: LH, SS, JH, LN, VMK, PRu, PRi; Writing—review and editing: LH, SS, JH, JSK, LN, VMK, PRu, PRi.

**Table S1.** Data characteristics of the whole-slide image cohort.

| | Total | Rapid mCSCC | Slow mCSCC | Non-mCSCC | p-value | Test |
|---|---|---|---|---|---|---|
| **Number of samples** | 112 | 26 | 28 | 58 | | |
| **Age at the day of sample** | | | | | 0.4173 | (a) |
| Median, y (IQR) | 78.0 (13.0) | 77.0 (9.0) | 78.5 (16.0) | 78.5 (15.0) | | |
| Mean, y (SD) | 75.7 (10.9) | 74.3 (10.2) | 74.0 (13.6) | 77.1 (9.7) | | |
| Range, y | 65.0 | 47.0 | 60.0 | 38.0 | | |
| Missing, n (%) | 0 | 0 | 0 | 0 | | |
| **Gender** | | | | | 0.1527 | (b) |
| Male, n (%) | 78 (69.6) | 15 (57.7) | 23 (82.1) | 40 (69.0) | | |
| Female, n (%) | 34 (30.4) | 11 (42.3) | 5 (17.9) | 18 (31.0) | | |
| Missing, n (%) | 0 | 0 | 0 | 0 | | |
| **Nature of the tissue specimen** | | | | | 0.1900 | (b) |
| Resection, n (%) | 99 (88.4) | 21 (80.8) | 27 (96.4) | 51 (87.9) | | |
| Biopsy, n (%) | 13 (11.6) | 5 (19.2) | 1 (3.6) | 7 (12.1) | | |
| Missing, n (%) | 0 | 0 | 0 | 0 | | |
| **Number of local recurrences** | | | | | 0.0003* | (b) |
| Primary tumor, n (%) | 79 (70.5) | 13 (50.0) | 17 (60.7) | 49 (84.5) | | |
| One recurrence, n (%) | 20 (17.9) | 10 (38.5) | 3 (10.7) | 7 (12.1) | | |
| Two or more, n (%) | 13 (11.6) | 3 (11.5) | 8 (28.6) | 2 (3.4) | | |
| Missing, n (%) | 0 | 0 | 0 | 0 | | |
| **Location, high/low risk areas** | | | | | 0.2162 | (b) |
| High risk areas, n (%) | 47 (41.9) | 15 (57.7) | 10 (35.7) | 22 (37.9) | | |
| Low risk areas, n (%) | 64 (57.1) | 11 (42.3) | 18 (64.3) | 35 (60.3) | | |
| Missing, n (%) | 1 (0.9) | 0 | 0 | 1 (1.7) | | |
| **Location** | | | | | | |
| Auricle/Pre-/Retroauricular, n (%) | 22 (19.6) | 5 (19.2) | 6 (21.4) | 11 (19.0) | | |
| Temple, n (%) | 17 (15.2) | 5 (19.2) | 2 (7.1) | 10 (17.2) | | |
| Nose, n (%) | 7 (6.3) | 0 (0) | 2 (7.1) | 5 (8.6) | | |
| Scalp, n (%) | 10 (8.9) | 1 (3.8) | 1 (3.6) | 8 (13.8) | | |
| Forehead, n (%) | 5 (4.5) | 2 (7.7) | 3 (10.7) | 0 (0) | | |
| Orbita, n (%) | 4 (3.6) | 2 (7.7) | 2 (7.1) | 0 (0) | | |
| Lip, n (%) | 8 (7.1) | 5 (19.2) | 2 (7.1) | 1 (1.7) | | |
| Cheek, n (%) | 12 (10.7) | 0 (0) | 1 (3.6) | 11 (19.0) | | |
| Neck, n (%) | 4 (3.6) | 1 (3.8) | 2 (7.1) | 1 (1.7) | | |
| Torso, n (%) | 2 (1.8) | 0 (0) | 1 (3.6) | 1 (1.7) | | |
| Upper limb, n (%) | 11 (9.8) | 2 (7.7) | 3 (10.7) | 6 (10.3) | | |
| Lower limb, n (%) | 9 (8.0) | 3 (11.5) | 3 (10.7) | 3 (5.2) | | |
| Missing, n (%) | 1 (0.9) | 0 | 0 | 1 (1.7) | | |
| **Histological grade** | | | | | 0.0514 | (b) |
| 1, n (%) | 46 (41.1) | 10 (38.5) | 7 (25.0) | 29 (50.0) | | |
| 2, n (%) | 41 (36.6) | 11 (42.3) | 15 (53.6) | 15 (25.9) | | |
| 3, n (%) | 13 (11.6) | 5 (19.2) | 4 (14.3) | 4 (6.9) | | |
| Missing, n (%) | 12 (10.7) | 0 | 2 (7.1) | 10 (17.2) | | |
| **Diameter** | | | | | 0.0001* | (b) |
| <10 mm, n (%) | 24 (21.4) | 0 (0) | 3 (10.7) | 21 (36.2) | | |
| 10-19.9 mm, n (%) | 39 (34.8) | 6 (23.1) | 11 (39.3) | 22 (37.9) | | |
| 20-29.9 mm, n (%) | 13 (11.6) | 5 (19.2) | 1 (3.6) | 7 (12.1) | | |
| ≥30 mm, n (%) | 28 (25.0) | 12 (46.2) | 8 (28.6) | 8 (13.8) | | |
| Missing, n (%) | 8 (7.1) | 3 (11.5) | 5 (17.9) | 0 | | |
| **Clark's level** | | | | | <0.0001* | (b) |

| | | | | | | |
|---|---|---|---|---|---|---|
| 2-4 tumor, n (%) | 47 (42.0) | 2 (7.7) | 3 (10.7) | 42 (72.4) | | |
| 5 tumor, n (%) | 61 (54.5) | 21 (80.8) | 24 (85.7) | 16 (27.6) | | |
| Missing, n (%) | 4 (3.6) | 3 (11.5) | 1 (3.6) | 0 | | |
| **Perineural invasion** | | | | | 0.1088 | (b) |
| No, n (%) | 109 (97.3) | 25 (96.2) | 26 (92.9) | 58 (100.0) | | |
| Yes, n (%) | 3 (2.7) | 1 (3.8) | 2 (7.1) | 0 (0) | | |
| Missing, n (%) | 0 | 0 | 0 | 0 | | |
| **Lymphovascular invasion** | | | | | 1.000 | (b) |
| No, n (%) | 105 (93.6) | 23 (88.5) | 26 (92.9) | 56 (96.6) | | |
| Yes, n (%) | 4 (3.6) | 1 (3.8) | 1 (3.6) | 2 (3.4) | | |
| Missing, n (%) | 3 (2.7) | 2 (7.7) | 1 (3.6) | 0 | | |
| **Invasion beyond subcutaneous fat** | | | | | <0.0001* | (b) |
| No, n (%) | 72 (64.3) | 10 (38.5) | 13 (46.4) | 49 (84.5) | | |
| Yes, n (%) | 38 (33.9) | 15 (57.7) | 14 (50.0) | 9 (15.5) | | |
| Missing, n (%) | 2 (1.8) | 1 (3.8) | 1 (3.6) | 0 | | |
| **AJCC-8** | | | | | <0.0001* | (b) |
| T1, n (%) | 54 (48.2) | 3 (11.5) | 7 (25.0) | 44 (75.9) | | |
| T2, n (%) | 7 (6.3) | 3 (11.5) | 1 (3.6) | 3 (5.2) | | |
| T3, n (%) | 42 (37.5) | 18 (69.2) | 16 (57.1) | 8 (13.8) | | |
| T4a-T4b, n (%) | 7 (6.3) | 1 (3.8) | 3 (10.7) | 3 (5.2) | | |
| Missing, n (%) | 2 (1.8) | 1 (3.8) | 1 (3.6) | 0 | | |
| **BWH** | | | | | <0.0001* | (b) |
| T1, n (%) | 45 (40.2) | 2 (7.7) | 7 (25.0) | 36 (62.1) | | |
| T2a, n (%) | 25 (22.3) | 6 (23.1) | 8 (28.6) | 11 (19.0) | | |
| T2b, n (%) | 26 (23.2) | 13 (50.0) | 7 (25.0) | 6 (10.3) | | |
| T3, n (%) | 12 (10.7) | 4 (15.4) | 5 (17.9) | 3 (5.2) | | |
| Missing, n (%) | 4 (3.6) | 1 (3.8) | 1 (3.6) | 2 (3.4) | | |

CSCC, cutaneous squamous cell carcinoma; mCSCC, metastatic CSCC; non-mCSCC, non-metastatic CSCC; AJCC-8, American Joint Committee on Cancer, 8th edition; BWH, Brigham and Women's Hospital staging system; Location, High risk areas: Auricle, preauricle, retroauricle, temple, lip. (a) Kruskal-Wallis Test; (b) Fisher’s Exact Test Two-sided. Note. All percentages may not total 100% due to rounding. P values $< 0.05$ were considered statistically significant and are indicated by an asterisk (*).

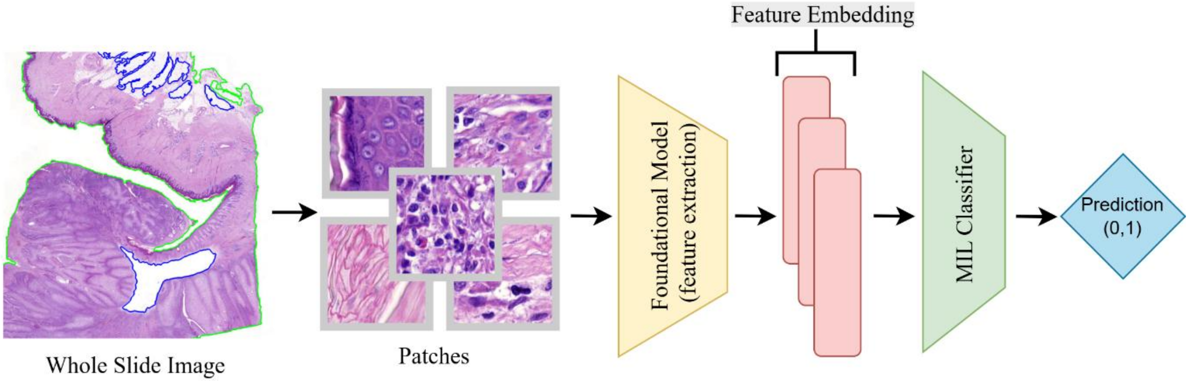


**Figure S1.** Workflow for artificial intelligence-based classification of whole-slide images (WSI).

WSIs were divided into smaller image patches, which were processed with a foundation model for feature extraction. The resulting feature embeddings were then analyzed using a multiple instance learning (MIL) classifier to generate slide-level predictions. This framework was applied across different tissue compartments: the full WSI, tumor with the 500 µm tumor-adjacent region, non-tumor tissue alone, and tumor tissue alone.

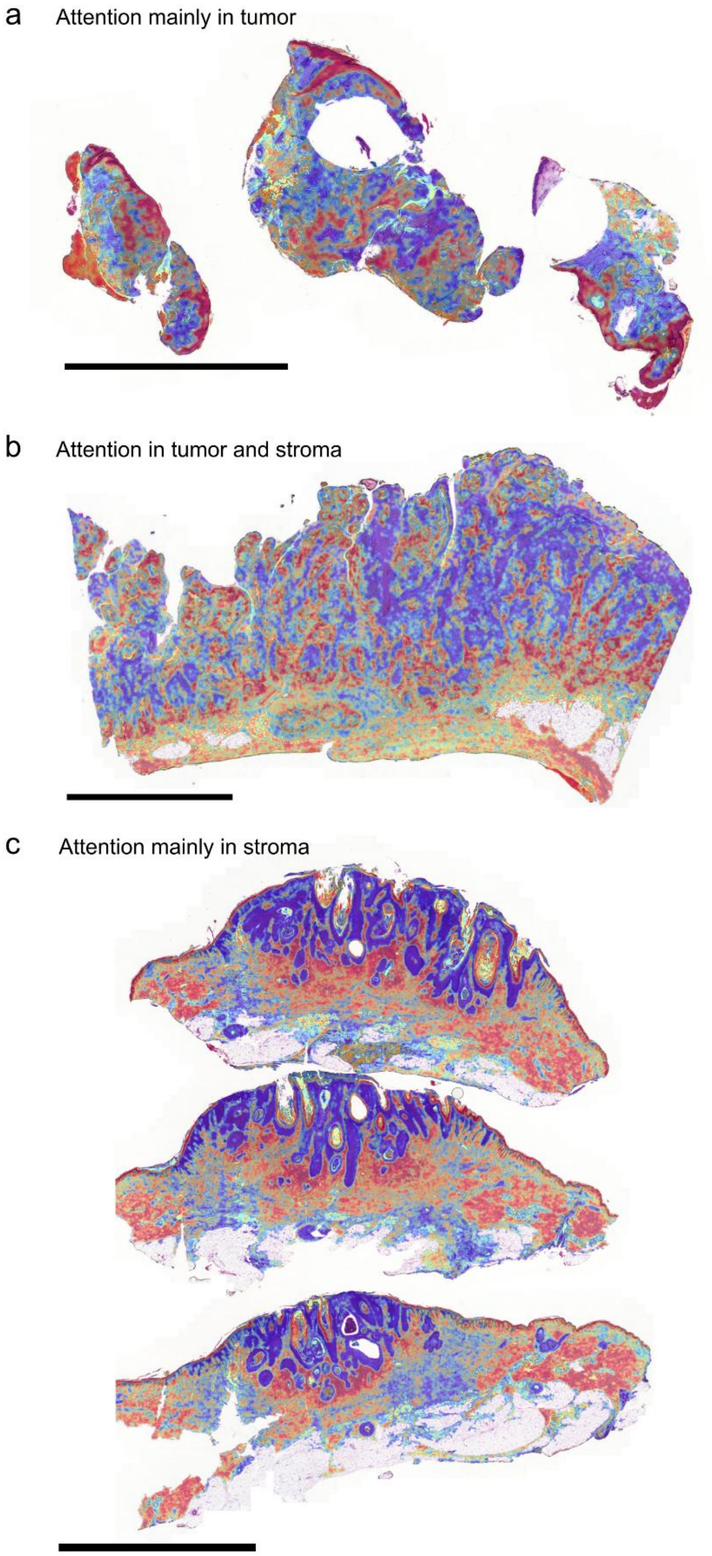


**Figure S2. Representative attention heatmaps illustrating the categories used to characterize the distribution of attention.** The heatmaps illustrate the three categories used to characterize the spatial distribution of attention. Regions with high attention weights were located **(a)** mainly within the tumor, **(b)** in both tumor and stroma, or **(c)** mainly within the stroma. Scale bars, **(a)** 5 mm, **(b)** 5 mm, and **(c)** 8 mm.

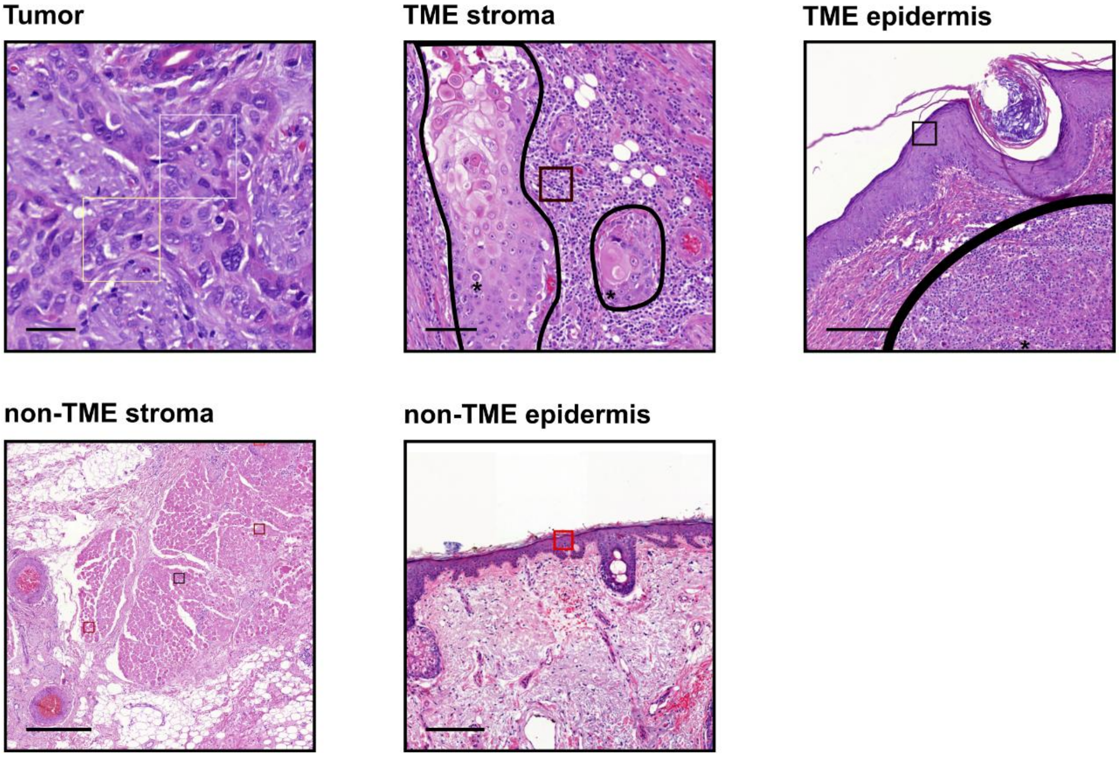


**Figure S3. Representative examples of different spot location classes with most predictive regions of interest.** During characterization of AI-derived regions of interest, spots were categorized into five classes based on their location: tumor, tumor microenvironment (TME) stroma, TME epidermis, non-TME stroma, and non-TME epidermis. Small squares in each images represents AI-derived regions of interests. In TME stroma and TME epidermis the tumor is bordered with black lines. The TME was defined as the tissue region extending 500 µm from the tumor edge; whereas beyond this margin were classified as non-TME. Scale bars: tumor, 40 µm; TME stroma, 120 µm; TME epidermis, 200 µm; non-TME stroma, 40 µm; non-TME epidermis, 200 µm.

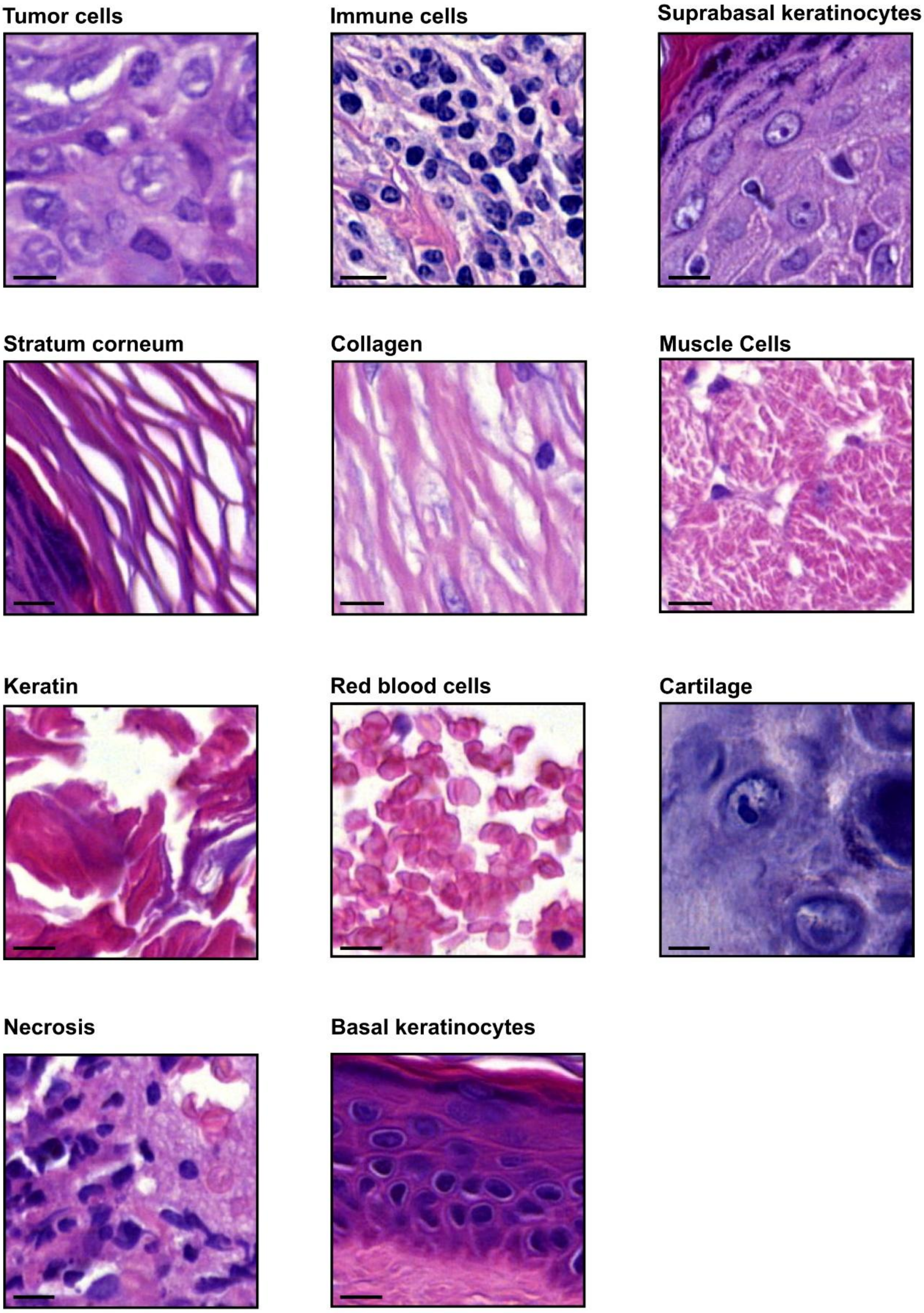


**Figure S4. Representative examples of different spot content classes with most predictive regions of interest.** During characterization of AI-derived regions of interest, individual spots were categorized according to their dominant histological content into the following classes: tumor cells, immune cells, suprabasal keratinocytes, basal keratinocytes, stratum corneum, collagen, muscle cells, keratin, red blood cells, cartilage, and necrosis. Scale bars: 10 µm.

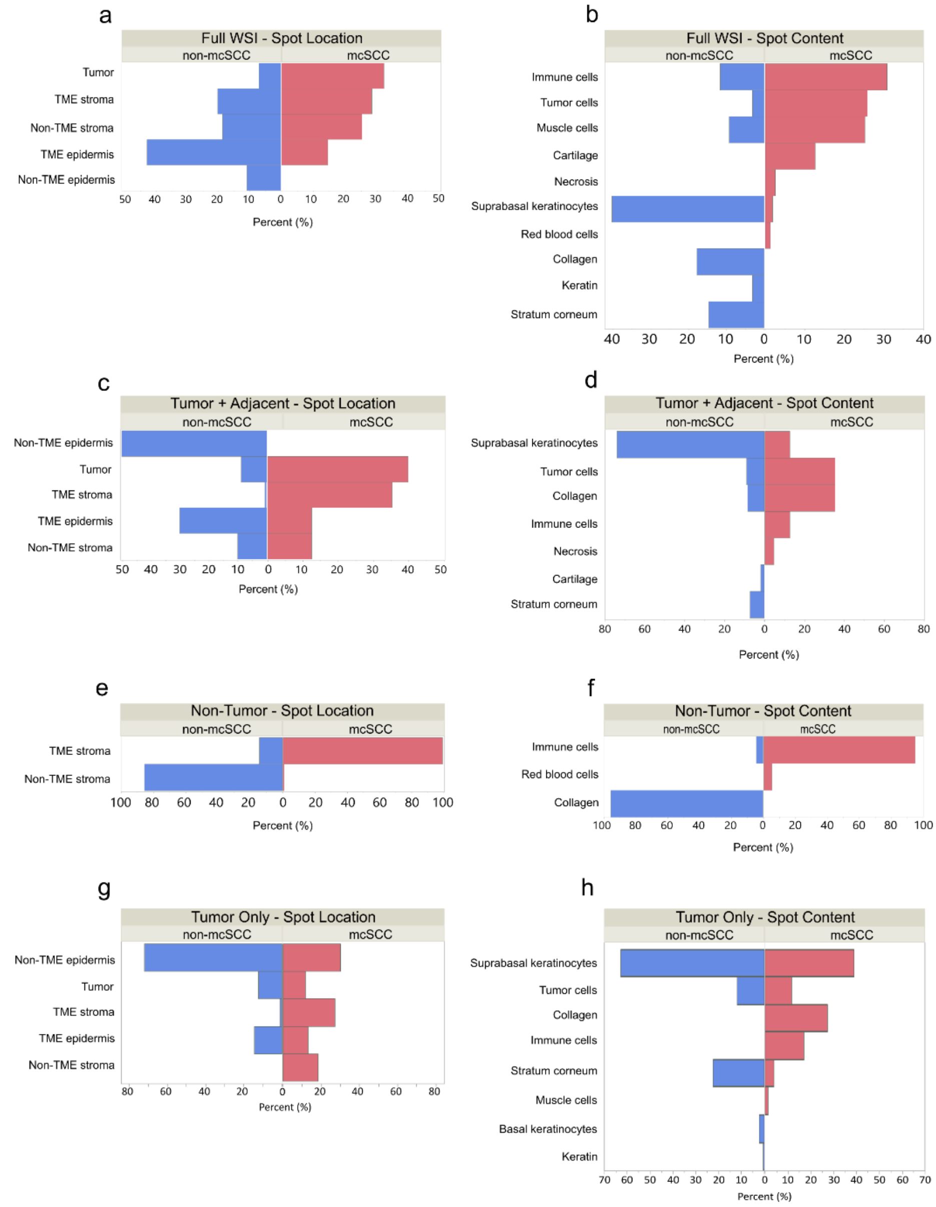


**Figure S5. Tissue content and location of high-attention ROIs from correctly classified CSCCs across four AI models.** Regions of interest (ROIs) were selected from the 20 patches with the highest attention weights per tumor and model. The test cohort comprised 17 tumors (metastatic CSCC, mCSCC, n =8, non-metastatic CSCC, non-mCSCC, n=9). The distributions shown include retained ROIs from tumor correctly classified as mCSCC or non-mCSCC, based on comparison with actual metastatic status. ROIs were classified according to tissue content and location. **(a-b):** Full WSI model (n=287 ROIs). **(c-d)**: Tumor + Adjacent tissue (n=279 ROIs). **(e-f):** Non-Tumor model (n=257 ROIs). **(g-h)**: Tumor-only model (n=255 ROIs). TME epidermis and TME stroma refer to tissue within a 500 μm margin outside the annotated tumor boundary; corresponding non-TME categories refer to tissue beyond this margin.

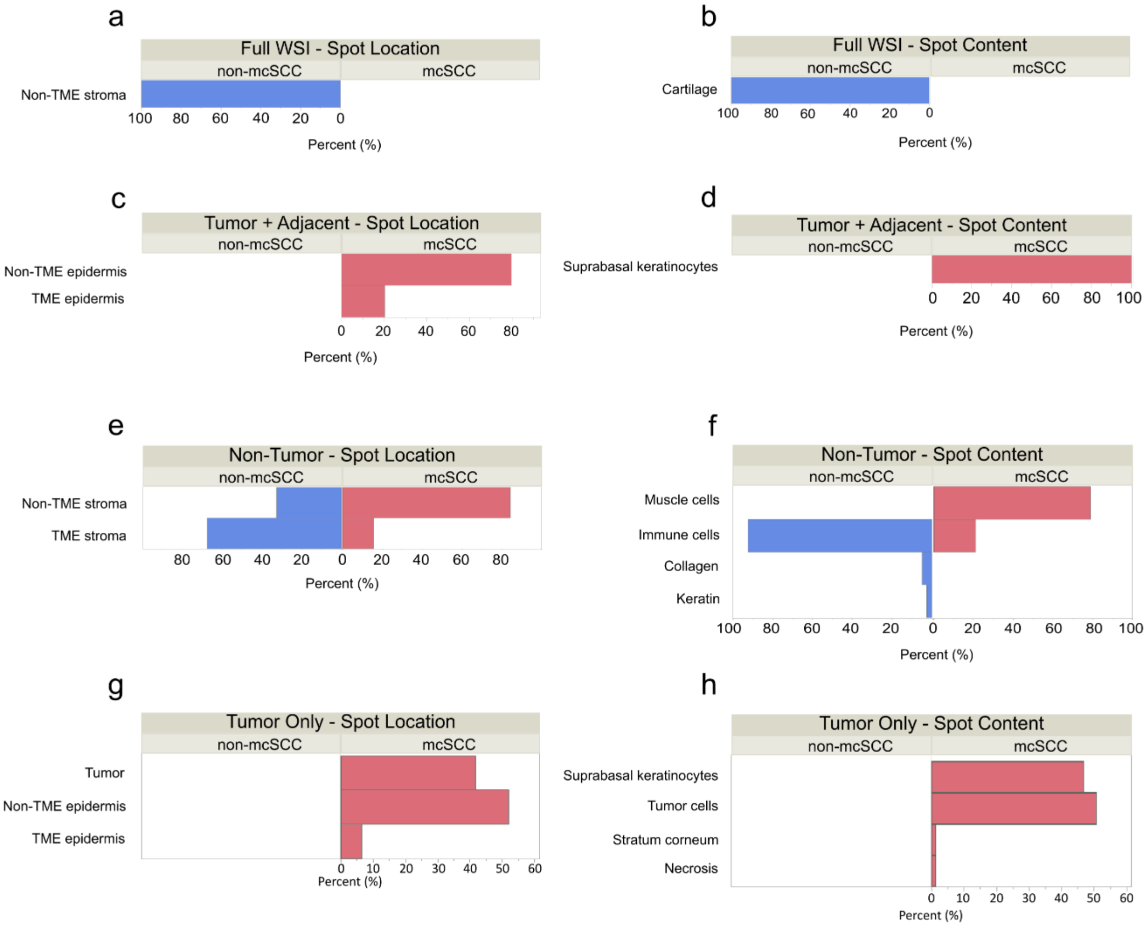



**Figure S6. Tissue content and location of high-attention ROIs from incorrectly classified CSCCs across four AI models.** For each tumor and model, the 20 patches with the highest attention weights were selected as regions of interest (ROIs). The test cohort comprised 17 tumors, eight metastatic CSCCs (mCSCCs) and nine non-metastatic CSCCs (non-mCSCCs). The distributions shown include retained ROIs from incorrectly classified tumors, grouped by actual metastatic status: mCSCCs predicted as non-mCSCCs and non-mCSCCs predicted as mCSCC. ROIs were classified according to tissue content and location. **(a-b):** Full WSI model (n=20 ROIs). **(c-d)**: Tumor + Adjacent tissue (n=59 ROIs). **(e-f)**: Non-Tumor model (n= 54 ROIs). **(g-h):** Tumor-only model (n=77 ROIs). TME epidermis and TME stroma refer to tissue within a 500 µm margin outside the annotated tumor boundary; corresponding non-TME categories refer to tissue beyond this margin.
